# Transtibial Prosthetic Socket Failures in Real-World Use

**DOI:** 10.64898/2026.11.27.26369153

**Authors:** L Russell, S Liu, F Gariboldi, P Georga, A Cutti, J Erenstone, A Dickinson

## Abstract

**Introduction:** Prosthetic sockets are typically replaced following loss of fit before structural failure, thanks to established materials and manufacturing expertise. Emerging fabrication technologies offer opportunities to reduce weight and engineer stiffness and heat transfer but could reduce safety margins and increase patient risk. Publications describe socket failures under idealised laboratory-based test conditions, but a knowledge barrier between prosthetists or technicians and researchers or engineers means that very little evidence from real-world use is available.

**Study Aim:** to characterise damage and failures occurring during real-world socket use.

**Materials and Methods:** Prosthetists and technicians completed a survey describing observed damage and failures, including locations, materials and potential causes, and were invited to provide photographic evidence.

**Results:** Content analysis of 58 responses identified failure mechanisms associated with environmental conditions, loading, artefacts of manufacture and use which are not represented in laboratory testing. Across multiple materials and manufacturing methods, proximal socket damage was reported >1.85 times more frequently than the distal failures which are predominant in the lab-based testing literature. Findings indicate testing and simulation should use support structures (‘mock limbs’) that replicate residual-limb compliance to reproduce proximal in-service stress concentrations, and should consider additional loading conditions, notably kneeling. The results also provide new insights into published in-service structural failures, including potential influences of material and processing quality on strength.

**Conclusions:** This crowdsourced approach delivers new knowledge exchange between prosthetics professionals and engineers, which might support more representative preclinical testing and simulation, and thus improved outcomes for prosthetic limb users without compromising safety.

## Introduction

Lower limb prosthetic sockets are more likely to cease to fit and be replaced before they experience structural failure^1^, largely thanks to over-fabrication and long-established materials and know-how^2^. In an era where fabrication technologies are changing fast, including adjustable sockets and additive manufacturing (AM), prosthetists and technicians have new flexibility to reduce weight, and engineer stiffness and heat transfer, but such optimisation may well reduce safety margins, and patient risk must be avoided. Accordingly, the AOPA Socket Guidance Workgroup is developing standardised testing methods for socket structural integrity^3,4^.

However, despite vast experience amongst professional prosthetics care providers and technicians, the scientific literature includes very little evidence on how sockets fail in real-world use, certainly in comparison to other medical devices which might be surgically implanted, and for whom failures are often reportable to regulatory or government bodies^Footnote 1^. It is acknowledged that progressive damage in a prosthetic socket is less critical than the failure of an orthopaedic or cardiovascular implant, however this important knowledge barrier limits the available data for researchers and engineers to assess new designs and materials, and to validate new testing and simulation methods.

At the time of writing only four reports in the scientific literature include descriptive and photographic evidence of prosthetic socket failures which occurred *in vivo*, i.e. in normal use, which are all published since 2021, by three groups, referring to transtibial prostheses. Three refer to small-cohort trials of experimental, additive-manufactured (AM) devices in low-resource settings, one in Cambodia over 4 weeks^5^ compared to an ICRC Polypropylene Technologies control, and two in Sierra Leone over 2.5 years follow-up^6,7^. The fourth describes a larger cohort cross-sectional study of people with conventional (non-experimental) prostheses in India ^8^. The device failure literature tends to focus more on comfort, fit, function and broader satisfaction^9^.

Conversely, the literature features far more *in vitro* testing failure information^10^, most of which employs a modification of ISO10328. However, this Standard was not intended to assess the socket structural integrity as a whole. It specifies a support structure for testing off-the-shelf prosthetic components, which was its original scope, but it does not formally specify a mock residual limb required for socket testing, and it is limited to loads associated only with initial and terminal stance during gait.

Altogether, there is uncertainty whether previously employed test standards are appropriate for application to sockets, and limited real-world / *in vivo* data to confirm this or to validate new testing standards. This knowledge gap may indicate that technologists have limited information to understand the potential failure modes of their new material, fabrication and structural developments.

Therefore, this study’s objective was to develop an understanding of the damage and failure modes displayed by prosthetic sockets during *in vivo* use.

## Methods

To address this objective, the selected study design was a questionnaire for prosthetists and technicians, to survey a diverse range of views and experiences of socket damage and failure at minimal cost and effort to the participants. A three-stage questionnaire was designed and ethical approval was granted (ERGO113690). Participants provided i) information about their level of experience, geographical location and volume of practice, ii) a summary of their main observations of socket damage and failure considering locations, materials and potential causes, and iii) were then invited to share specific photographic evidence of failures and contextual information.

Eligible participants met inclusion criteria of being practising or trainee prosthetists or technicians who consented to participate anonymously. The questionnaire was administered primarily via Qualtrics XM (Silver Lake Technology Management LLC, CA, USA) circulated via professional networks, and following potential participant requests an ethics amendment was approved to circulate an alternative Microsoft Word version.

Free-text responses were processed via content analysis with inductive coding, to allow patterns to emerge from the data without imposing a coding framework^11^. Responses were read in full to establish a ‘sentence’ unit of assessment and generate initial open codes close to participants’ wording. Related codes were then condensed and, where appropriate, refined into main- and sub-categories. Two researchers (SL & AD) independently coded a subset (n=42) and resolved discrepancies through discussion before finalising the category structure. Finally, photographic evidence was collated and compared with the main reported failure modes emerging from the content analysis.

## Results

Fifty-seven responses were received from respondents with a range of experience and primarily working in Africa, Asia, Europe and North America (Table 1).

**Table 1:** respondents’ characteristics.

| **Region** | **Frequency** |
|---|---|
| Africa | 5 (9%) |
| Asia | 11 (19%) |
| Europe | 14 (24%) |
| North America | 27 (47%) |
| South America | 0 (0%) |
| Australia/Oceania | 1 (2%) |
| **Experience** | **Frequency** |
| 0-5 years | 9 (16%) |
| 6-10 years | 15 (26%) |
| 11-20 years | 12 (21%) |
| Over 20 years | 22 (38%) |
| **Annual Practice Volume\*** | **Frequency** |
| 0-25 devices | 11 (25%) |
| 26-50 devices | 18 (41%) |
| 51-100 devices | 10 (23%) |
| Over 100 devices | 5 (11%) |

Notes: Percentages are of respondents (n=58). \*excludes respondents who did not state their centre’s annual practice volume instead of their personal practice volume.

Considering damage locations (Figure 1), 32 respondents reported damage at the distal connector or other socket hardware (55% of respondents), whereas 49 (86% of respondents) reported damage to the socket excluding involvement of the distal connector. Seven respondents (13%) reported ‘Other’ but these were all excluded as ineligible based on their written descriptions, such as damaged components unrelated to the socket (damaged or misaligned feet, etc.), or comments that socket failures are very rare. Amongst respondents who specified damage locations (n=57), the proximal brim was reported nearly twice as frequently (n=50, 88% of respondents) as the distal end (n=27, 47% of respondents). Twenty respondents (35%) reported damage both proximally and distally; the majority (n=30, 53%) reported proximal damage alone, and only seven (12%) reported distal damage alone.

**Figure 1:**
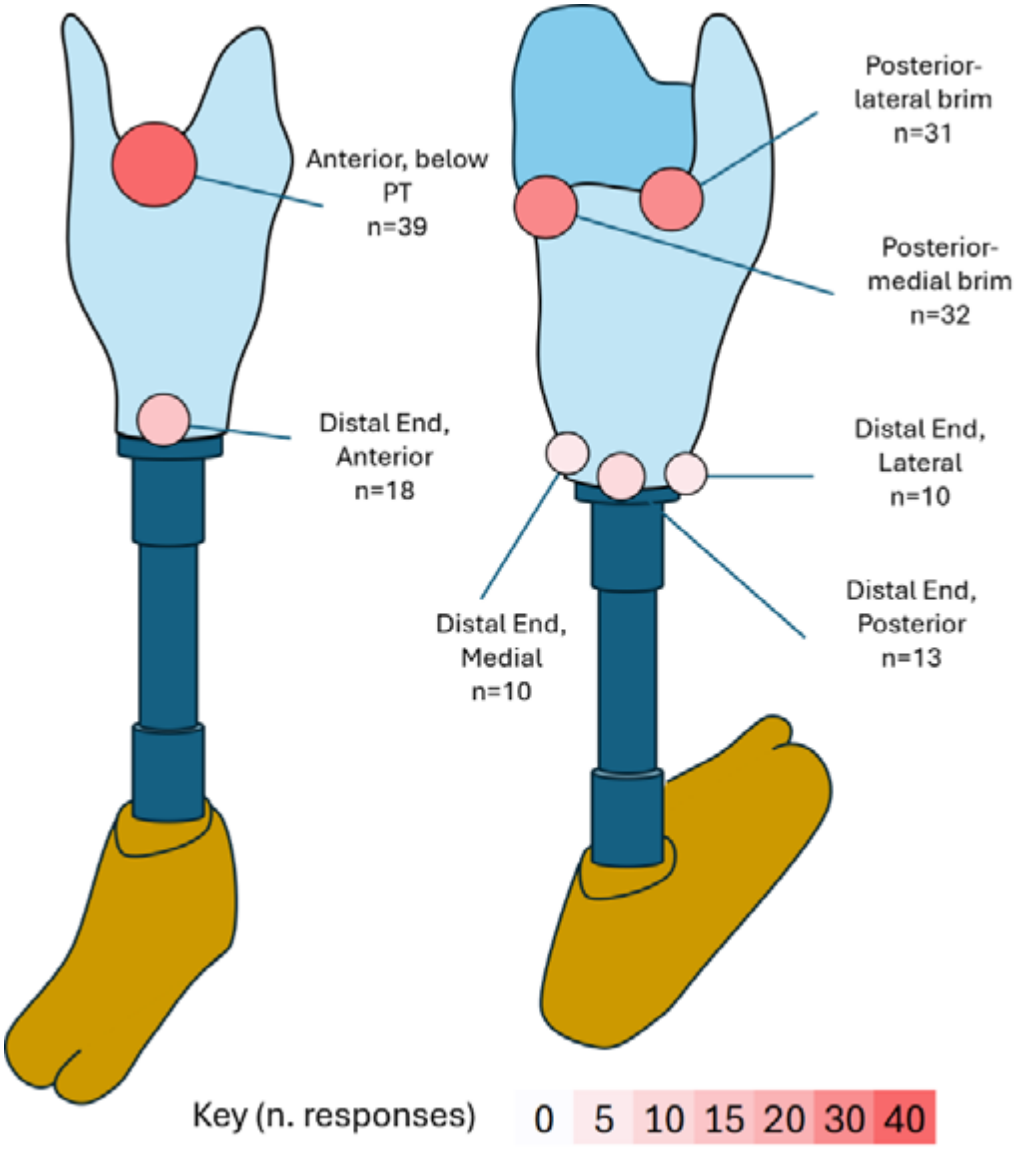
frequency of responses of damage locations on the socket. All responses of ‘Other’ (n=7) were separate comments or related to distal components outside the scope of the present study.

Moving on to content analysis of free-text responses, a variety of damage types and failure mechanisms emerged (Table 2, Figure 2, Figure 3). Thirty-three descriptions were provided of damage at the connection of distal components. Of these, the most common location of failure was the socket failing around the adapter (n=16, 49%), followed by failure of the adapter component(s) (n=9, 27%), and less common forms of damage included loosening, deformation and creaking. Considering socket damage *excluding* distal connections, 53 descriptions were provided, the most common of which were cracking (n=28, 53%), delamination (n=10, 19%) and abrasion (n=5, 9%).

**Table 2:** content analysis from text descriptions of damage and failure, considering categories of damage/failure types, suspected causes and scenarios. Frequency reports the count of categorised responses, not respondents.

|  |  | **Frequency** |
|---|---|---|
| **Damage/failure type involving the distal connection** |  | **33** |
| Failure, comprising: | Socket fails around adapter | 16 |
|  | Adapter / plate fails within socket | 9 |
|  | Connecting screws / nuts fail | 4 |
| Loosening |  | 2 |
| Deformity |  | 1 |
| Creaking |  | 1 |
| **Damage/failure excluding the distal connection** |  | **53** |
| Cracking |  | 28 |
| Delamination* |  | 10 |
| Abrasion |  | 5 |
| Tearing |  | 2 |
| Broken Revo string |  | 1 |
| Deliberate damage |  | 1 |
| **Damage and failure details** |  |  |
| Device-related causes: | Product / material defect | 2 |
|  | Errors during fabrication | 6 |
|  | Damage during fabrication | 1 |
|  | Modification during fitting | 6 |
|  | Thin walls | 2 |
|  | Poor socket fit | 1 |
| Scenario-related causes: | Accumulated Damage | 12 |
|  | Adverse Events, comprising: | 10 |
|  | Impact | 5 |
|  | Falls | 3 |
|  | Motor vehicle accident | 1 |
|  | Other (unspecified) | 1 |
|  | Kneeling | 6 |
|  | Wear and tear | 3 |
|  | Corrosion / environment | 2 |
|  | Water ingress and swelling | 2 |
|  | Donning | 1 |
| Specific user or residual limb descriptions** |  | 6 |

Notes: Groups within categories are ordered from most to least frequent, or where relevant to device-related causes, according to some potential temporal order. \* includes one ‘softening of laminate’; \*\* includes high weight, longer/bulkier limbs, active users

**Figure 2:**
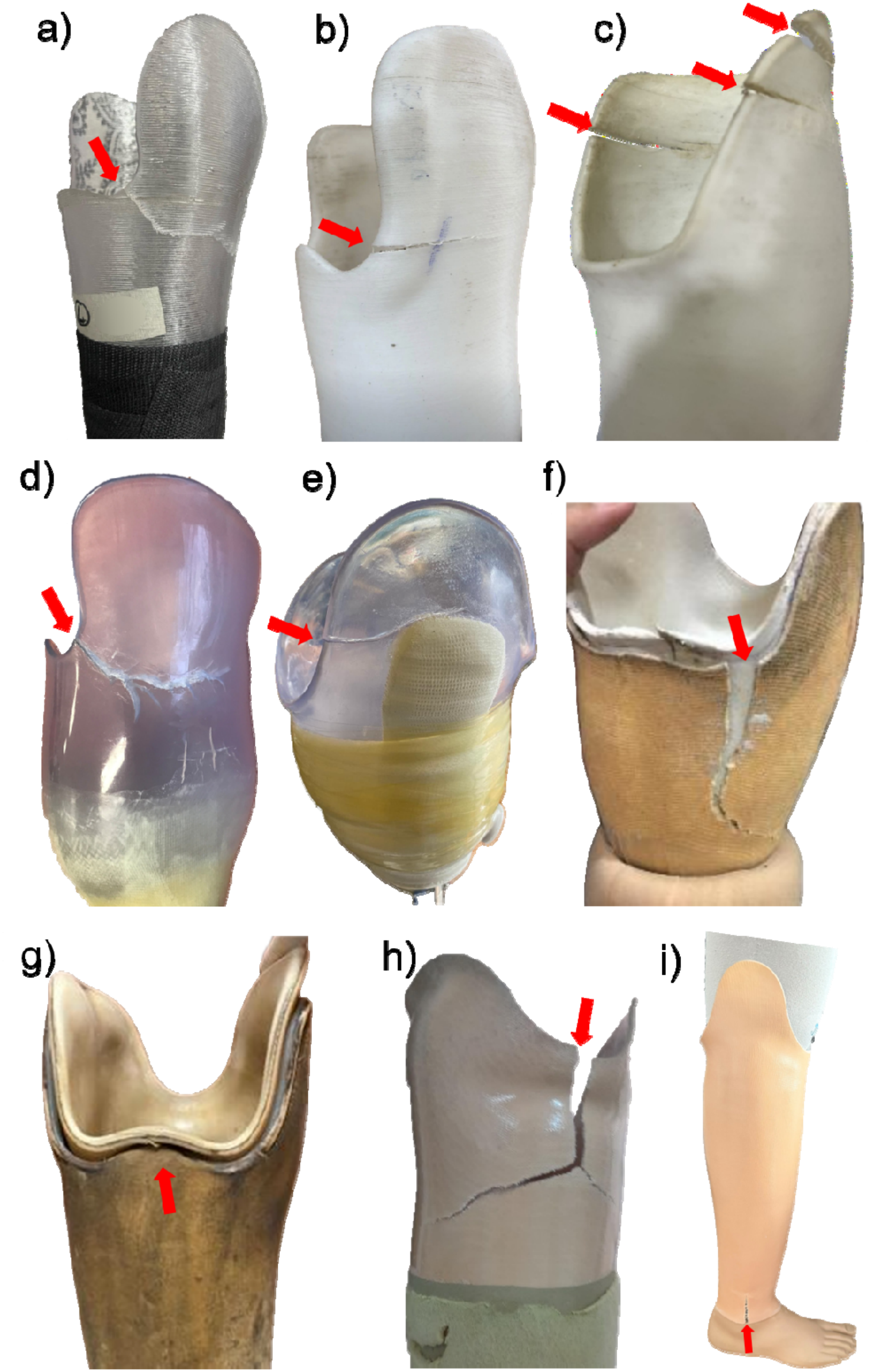
exemplar cracking and splitting-type damage photographs supplied by questionnaire respondents, with suspected crack origins indicated by arrows. Categorised damage types and failure modes primarily included cracks which evidently initiated at the posterior popliteal relief at the socket brim, across additive manufactured (a-c), temporary thermoplastic (d,e) and laminated socket materials (f). A case of posterior seam separation was also presented for a draped thermoplastic socket (g). Cracks initiating at the anterior patellar relief were also presented, less frequently (h). Finally, two respondents described socket wall of bath prostheses splitting, due to wooden distal components absorbing water and expanding (i). Two modes of cracking were observed in layered-additive manufactured devices, with crack growth across (a) or between (b,c) layers.

**Figure 3:**
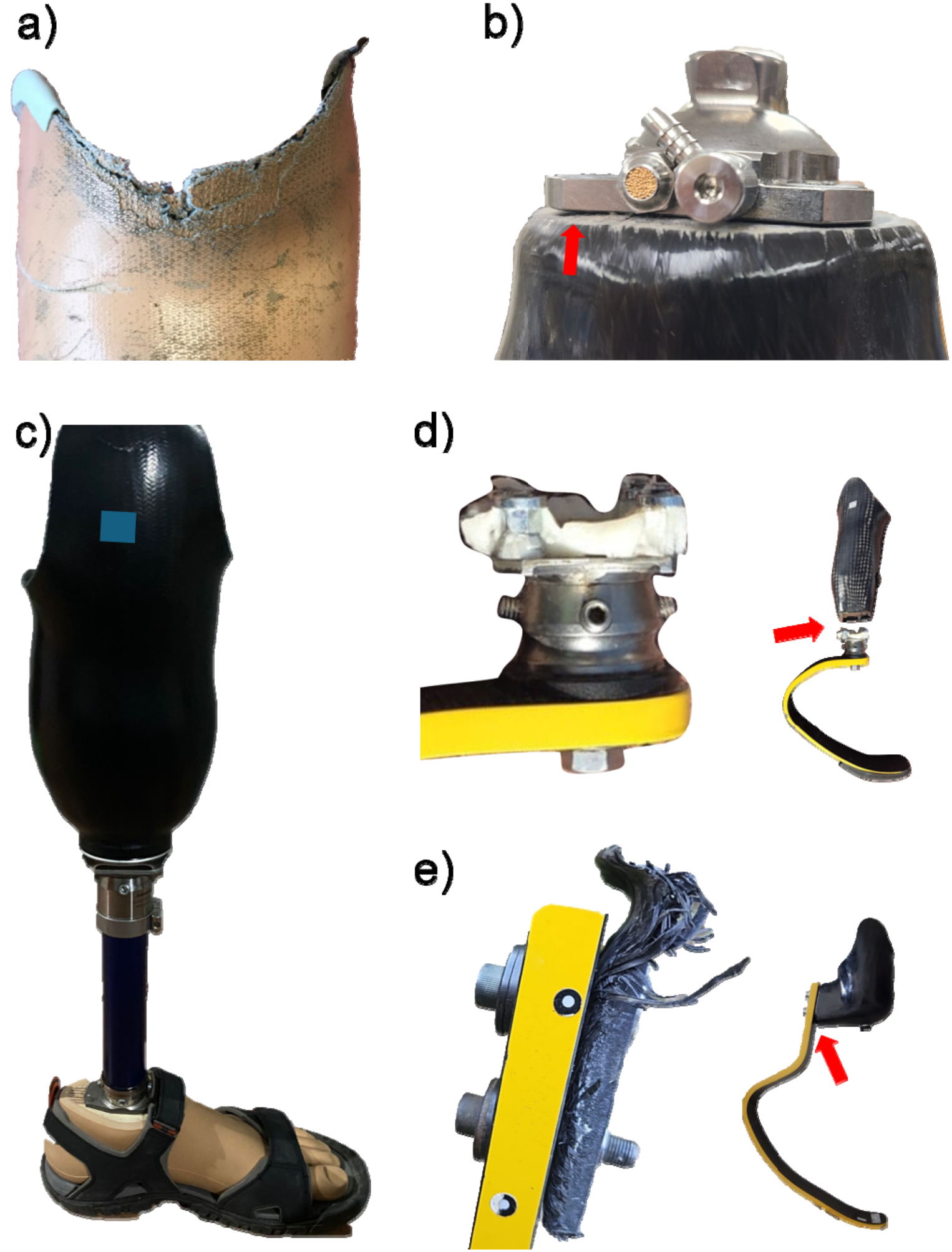
example photographs of less common, and distal connection-associated damage supplied by questionnaire respondents, with key features indicated by arrows. Several comments, and photograph cases described apparent crushing delamination on the anterior-proximal aspect of the socket below the patella, likely associated with kneeling (a). Manufacturing errors in a domed distal end were provided, representing a scenario which was expected to raise the risk of distal component connection failure (b; this socket was re-made instead of being given to the user). Photographs of distal component connection deformation varied from showing no gross visible damage (c) to complete failure, illustrated for two running devices, in the laminated-in adapter block (d) and in the socket wall (e). Note: e shows an un-failed device for context, as a full photo of the failed device was not provided.

Where respondents suggested potential causes (Table 2), some related to the device and others to the scenario of use, plus a few comments describing high-risk users (heavy weight, highly active) or residual limb morphologies (long, bulky). Example failures described users who had gained weight since device prescription, and who had not adhered to follow-up. Frequently mentioned device-related causes often related to fabrication (poor quality lamination, exclusively mentioned for distal connector failure) and to modification during fitting (primarily for proximal cracking, after thermal or mechanical adjustments to key rectifications affected material properties, reduced wall thickness, or introduced flaws). The majority of scenarios referred to accumulated damage over long-term use (n=12, equally split between connection and non-connection failures), plus damage arising from kneeling (n=6, and anterior-proximal socket) and other wear and tear (n=3, especially at the brim). A group of more discrete adverse event scenarios were reported, including impact, falls and road accidents (collectively n=10). Environmental factors were described by four respondents, considering both corrosion of metal distal connector components, and swelling of wooden connectors following water ingress causing the socket to split circumferentially, in bathing devices. Photographs submitted by respondents (examples in Figure 2 and Figure 3, from one month to over five years’ use) evidenced these descriptions.

## Discussion

### Failure and damage locations

Analysis of the survey responses revealed important insights. Respondents reported damage and failures occurring proximally over 1.7 times as frequently as distally. This contrasts with the collective literature on lab-based socket testing, which almost exclusively reports distal failures ^10^ but aligns with the small number of published in-service failures which have presented proximal cracking, especially initiating at the brim, across both AM and conventional thermoplastic sockets ^5–8^. Gariboldi et al’s 2022 review of lab-based testing identified 16 studies published since 1987, 13 of which applied an adaptation of ISO10328. All studies represented the terminal stance instant of gait (‘toe-off’, Figure 4b), described as ‘Condition II’ in ISO10328, and only three represented initial stance (‘heel-strike’, Condition I; Figure 4a). At the time of writing, six more recent studies were identified^12–17^ which all followed the observations from Gariboldi et al’s review, of exclusively distal failures. Two exceptions are Campbell et al 2018 ^18^ and Pousett et al 2019 ^19^, who report similar damage to that reported from van der Stelt et al’s two *in vivo* studies ^6,7^, namely cracking in the posterior wall apparently originating from the socket’s posterior-lateral brim relating to the limb’s popliteal region. These were two studies which stand out amongst those identified in Gariboldi et al’s review by using full (i.e., non-truncated) mock limbs, made from polyurethane resin, whereas most other studies used truncated mock limbs made from rigid polyethylene, plaster of Paris or cement. The predicted influence of a relatively compliant mock limb model upon proximal socket stress concentrations has also been demonstrated recently in finite element analysis from Kon and Yamamoto^20^, and experimental mechanics by Santi^21^. This may be further enhanced by a mock limb internal structure which more closely represents the tibia and fibula’s proximal wedge shapes, than a conventionally-used cylindrical rod.

**Figure 4:**
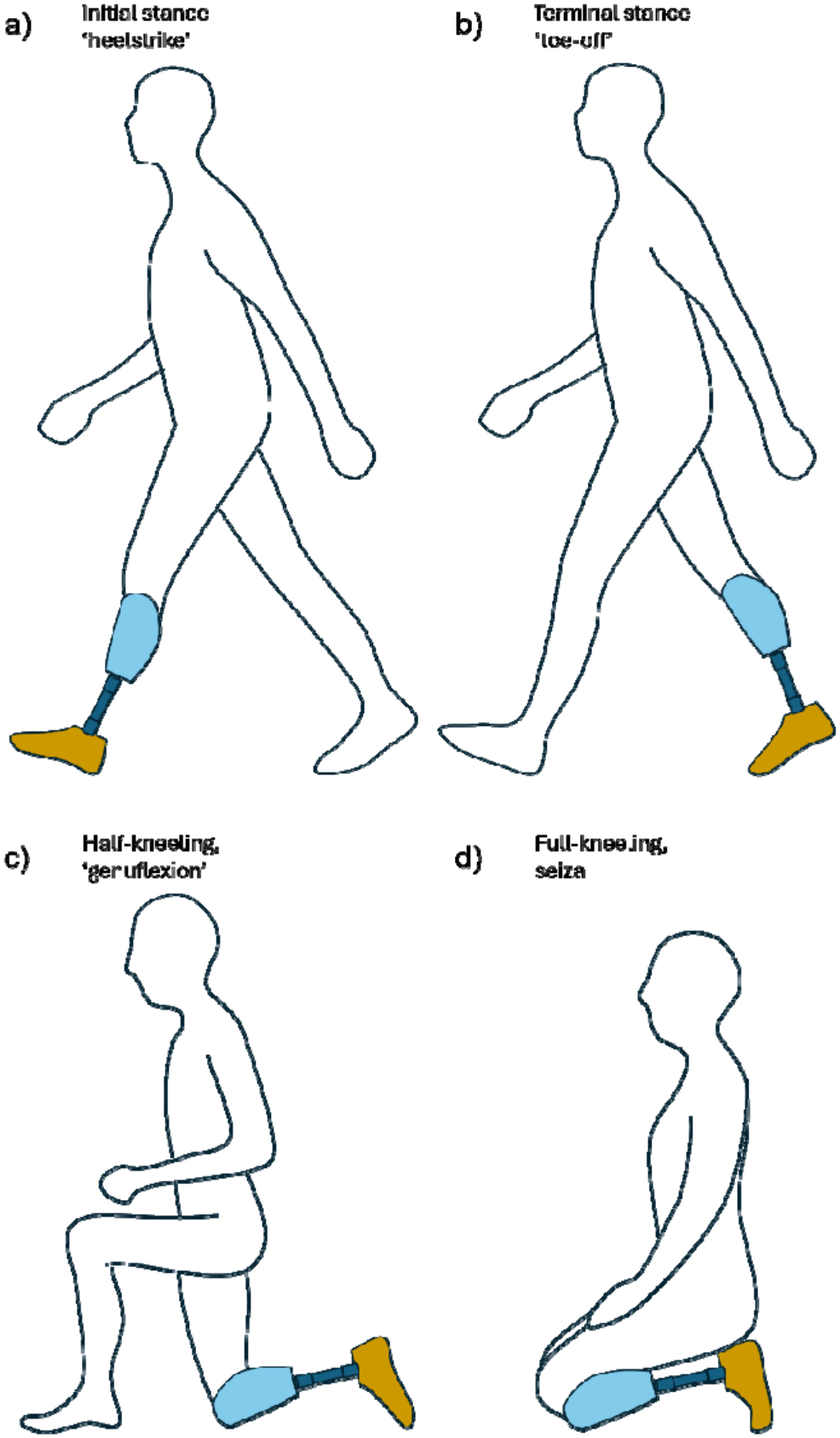
emerging load cases of importance extended beyond the (a) initial- and (b) terminal-stance phases of gait currently represented by ISO10328’s ‘Condition I’ and ‘Condition II’, respectively. Kneeling was the most frequently identified new loading scenario (c,d), alongside various accidental or traumatic impact cases.

### Stress concentrations and crack paths

An exemplar finite element analysis of a simplified transtibial socket under ISO10328 Condition II loading shows key tensile and compressive stress at the distal-posterior connection (Figure 5a and b, respectively), consistent with conventional distal failures. However, a principal stress vector plot also shows stress concentrations consistent with the proximal crack initiation sites observed in the photographic data provided by respondents, and maximum stress vectors which are perpendicular to the initial crack opening directions, at proximal brim locations under the patellar tendon and lateral popliteal relief (Figure 5c and d, respectively). The subsequent crack growth path may then be affected by structural properties (i.e. aligning with potential directional weaknesses in layered AM devices as seen in Figure 2a-c, covered more below) or directed by external reinforcement (Figure 2e), or progressing distally in more cylindrical or bulbous shaped sockets due to imposed loading (Figure 2f,h). The relative frequency with which proximal and distal damage mechanisms were reported might also reflect the clinical prosthetics community’s efforts to avoid the (potentially higher injury risking) distal failures, via reinforcement either in additional lamination layers or wall profile design in AM devices^16,17^. The present study does not suggest distal failures are of lower concern but identifies the importance of also considering proximal stress concentrations, especially with material and structural innovations.

**Figure 5:**
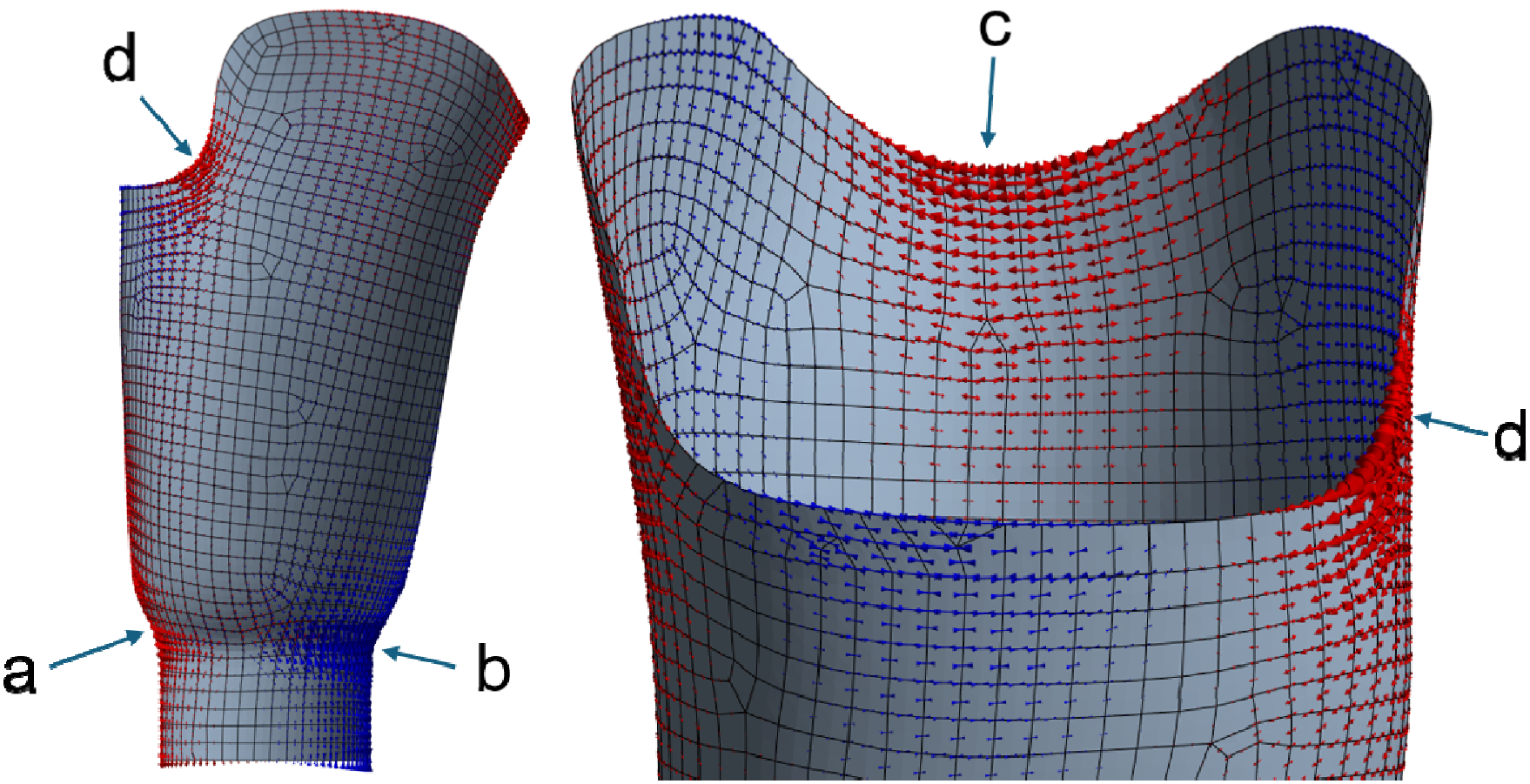
finite element analysis-predicted principal stress vectors in key distal and proximal brim locations in a simplified, right transtibial socket under ISO10328 Condition II loading (terminal stance). Lateral view is left, and close-up posterior view of brim is right. Red arrows denote first principal stress and blue arrows denote third principal stress, and arrowhead size indicates stress magnitude. This shows key tensile and compressive stress at the distal-posterior and distal-anterior connection (a and b, respectively), and tension at proximal brim locations under the patella tendon (c) and lateral popliteal relief (d), consistent with crack initiation sites in Figure 2.

### Other conditions not covered by laboratory-based tests

Further insights into the difference between lab and in-service damage and failure data come from the wider conditions devices experience in real world use. Some respondents linked proximal damage initiation to impact, abrasion, or ‘wear and tear’ to the brim, and components affected by corrosive or caustic environments, all of which are real-world usage scenarios and do not feature in reported lab testing procedures. Several respondents also linked crack initiation to socket shape modifications during the fitting process (Table 2), especially at proximal load-bearing sites, either via mechanical abrasion or thermal adjustment. Again, these are unlikely to be features of laboratory tests which are unlikely to be shape modified, and indeed are often un-rectified. Similarly, several respondents referred to antero-proximal damage (Figure 3a) which they associated with a kneeling scenario (Table 2, Figure 4c,d), remarking particularly on devices damaged during floor play by, or with, children.

### Influence of material and manufacturing methods

Looking at the wider collected dataset, sample sub-groups were too small and heterogeneous to evaluate formal correlations between socket damage and materials or fabrication methods, and these details were not provided by all respondents. However, proximal cracking was described frequently for all structural socket types (laminated composite devices, thermoplastic and check sockets, conventionally fabricated and additive manufactured; Figure 2) at short and long term. Conversely, and limiting to responses which explicitly provided material information, delamination was only described for composite (carbon fibre reinforced polymer, glass fibre reinforced polymer and resin sockets) and the failure mode of tearing and scenario of donning were exclusively mentioned for soft inserts or liners (e.g. TPU, thermoplastic polyurethane). Respondents also provided examples of increased cracking incidence tracked down to their supplier changing material formulation.

Focusing on AM sockets in more detail by considering individual cases submitted with photographic evidence, two different crack growth characteristics were observed. Cracking across print layers was reported for PETG (polyethylene terephthalate glycol) sockets (Figure 2a), evidently growing progressively, whereas cracking between layers was reported for an AM polypropylene (PP) device after only three months of use (Figure 2b), and a TPU insert after one month (Figure 2c). These trends were consistent with all three previously published studies reporting AM devices in real-world use, which may support their interpretation; van der Stelt et al’s evidence for Tough PLA (polylactic acid) sockets showed cracking across layers over 1-2yrs ^6,7^ whereas Ratto et al’s study reported between-layer failure of polyamide (nylon) sockets at one month ^5^. Given the between-layer cracking mechanism’s apparently much shorter time to failure, these different mechanisms might indicate an association between material or print quality and provide insights for structural improvement.

### Limitations, biases

The findings are limited to transtibial prosthetic devices, and are biased towards certain geographical regions, primarily North America, Europe and Asia, with only one response from Australia/Oceania and none from Central and South America. The study captures a broad range of socket materials and fabrication methods, levels of prosthetist or technician experience and practice volume, with evidence across settings on both long-established and more recent methods of socket design and production, and these factors did not have any clear influence upon the main identified damage and failure modes. However, these biases may influence the quantitative content analysis data, and there are likely to be additional damage and failure mechanisms that have not been identified, and a broad range of service provision settings, environmental, socio-cultural and technical factors that could not be addressed with this study design.

The survey study and its specific design were chosen to meet the principal objective of capturing a descriptive set of failure modes. To keep questions open and minimise complexity we did not ask in a structured way about specific componentry, connectors, suspension, etc., except in requesting details of failure photos. This inevitably precludes a systematic analysis of failure mode frequency, associated socket or device strengths, or any measures of durability (i.e. time to failure). The survey’s findings may however allow targeted future study into failure incidence with particular socket materials, fabrication methods or structures. Finally, this paper stops short of studying in detail the influence of prosthesis user characteristics of particular concern, despite a small number of respondents mentioning notable residual limb shapes, high patient weight and activity levels. The AOPA Socket Guidance Workgroup has recently published a consensus study to this end^4^.

## Conclusions

This study set out to develop an evidence base for prosthetic socket damage and failures observed in real-world use, where a communication gap exists between prosthetics professionals and researchers, especially the engineers who propose socket material and structural innovations. The survey shows the importance of also considering both distal and proximal stress concentrations, which might be achieved using (mock) residual limb models that have flexibility similar to that of the real limb. It also shows the importance of testing methods that replicate the conditions of real-world device fabrication and the full spectrum of in-service use, including more diverse load cases than gait alone, perhaps most notably, kneeling. Finally, evidence around failure modes potentially sheds new light on the small group of previously published in-service prosthetics structural failures, giving insights into potential influences of material or processing quality upon strength, especially for additive manufactured fabrication routes.

## Data Availability

All data produced in the present study are available upon reasonable request to the authors, and will be made available online upon publication of the work after peer review

## Disclaimers

The views expressed in the submitted article are the authors’ own and are not an official position of the institution or funder. Everyone who participated in the study did so voluntarily and their data are anonymised. Importantly, no liability or responsibility for the described damage or failures is implied or should be inferred.

## Study Approvals

Ethical approval for data collection was granted by the University of Southampton Ethics and Research Governance Office (ref. ERGO113690).

## Disclosure of Relationships and Activities

No authors have any relevant interests to declare.

## Acknowledgments

We gratefully acknowledge survey respondents, survey distributors including the American Orthotic and Prosthetic Association (AOPA), Louise Pulli and Jan Andrysek. We thank Merel van der Stelt for permitting use of an example image in the survey, and Exceed Worldwide for valuable discussions.

## Footnotes

Footnote 1 See for example the US Government’s Food and Drug Administration’s <u>‘MAUDE’ (Manufacturer and User Facility Device Experience)</u> Database, the European Union vigilance and post-market surveillance framework established under Regulation (EU) 2017/745 (MDR), supported by the <u>EUDAMED database</u>, and the UK Government’s <u>‘Yellow Card’ reporting scheme</u>.

## References

1. Dickinson AS, Gates L, Metcalf CD, et al. Understanding maintenance, repair, and replacement of prosthetic limbs using routinely-collected data: a retrospective study over three decades in Cambodia. J Glob Health. 2025;15:04135. doi:10.1101/2024.10.15.24315396

2. Gariboldi F, Cutti AG, Fatone S, et al. Mechanical testing of transtibial prosthetic sockets: a discussion paper from the American Orthotic & Prosthetic Association Socket Guidance Workgroup. Prosthet Orthot Int. 2023;47(1). doi:10.1097/PXR.0000000000000222

3. Dickinson AS, Nickel E, Fatone S, et al. Towards standardized methods for prosthetic socket mechanical testing. Prosthet Orthot Int. 2023;47(1). doi:10.1097/PXR.0000000000000221

4. Santi MG, Cutti AG, Steer J, et al. Consensus-based definition of critical mock limb shapes for mechanical testing of transtibial prosthetic sockets, by the AOPA Socket Guidance Workgroup. Med Eng Phys. 2027;IN PRESS. doi:10.1088/1873-4030/aecb76

5. Ratto M, Qua Hiansen J, Marshall J, et al. An International, Multicenter Field Trial Comparison between 3D-Printed and ICRC-Manufactured Transtibial Prosthetic Devices in Low-Income Countries. Journal of Prosthetics and Orthotics. 2021;33(1):54–69. doi:10.1097/JPO.0000000000000349

6. van der Stelt M, Stenveld F, Bitter T, Maal TJJ, Janssen D. Design Evaluation of FFF-Printed Transtibial Prosthetic Sockets Using Follow-Up and Finite Element Analysis. Prosthesis. 2022;4(4):589–599. doi:10.3390/prosthesis4040048

7. van der Stelt M, Brouwers L, Jalloh S, et al. Longevity and effectiveness of 3D-printed transtibial prosthetic sockets in rural Sierra Leone: A pilot study with 2.5-year follow-up. Prosthet Orthot Int. 2025;50(3):265–274. doi:10.1097/PXR.0000000000000465

8. Shahapurkar GS, Kashelkar R, Bapat GM. User-informed evidence on below-knee prosthetic socket failures, fit, and discomfort: insights from a cross-sectional study in India. Disabil Rehabil. Published online 2026. doi:10.1080/09638288.2026.2691630

9. Jensen JS, Craig JG, Mtalo LB, Zelaya CM. Clinical field follow-up of high density polyethylene (HDPE)-Jaipur prosthetic technology for trans-tibial amputees. Prosthet Orthot Int. 2004;28(3):230–244. doi:10.3109/03093640409167755

10. Gariboldi F, Pasquarelli D, Cutti AG. Structural testing of lower-limb prosthetic sockets: A systematic review. Med Eng Phys. Elsevier Ltd. 2022;99. doi:10.1016/j.medengphy.2021.103742

11. Stemler S. An Overview of Content Analysis. Practical Assessment, Research & Evaluation. 2001;7(17).

12. Mankai W, Brahim S Ben, Smida B Ben, Cheikh R Ben, Chafra M. Mechanical behavior of a lower limb prosthetic socket made of natural fiber reinforced composite. Journal of Engineering Research (Kuwait). 2021;9(2):269–277. doi:10.36909/jer.v9i2.8699

13. van der Stelt M, Verhamme L, Slump CH, Brouwers L, Maal TJJ. Strength testing of low-cost 3D-printed transtibial prosthetic socket. Proc Inst Mech Eng H. 2022;236(3):367–375. doi:10.1177/09544119211060092

14. Gariboldi F, Scapinello M, Petrone N, Migliore GL, Teti G, Cutti AG. Static strength of lower-limb prosthetic sockets: An exploratory study on the influence of stratigraphy, distal adapter and lamination resin. Med Eng Phys. 2023;114. doi:10.1016/j.medengphy.2023.103970

15. Ramlee MH, Ammarullah MI, Mohd Sukri NS, Faidzul Hassan NS, Baharuddin MH, Abdul Kadir MR. Investigation on three-dimensional printed prosthetics leg sockets coated with different reinforcement materials: analysis on mechanical strength and microstructural. Sci Rep. 2024;14(1). doi:10.1038/s41598-024-57454-8

16. Kim S, Yalla S V., Shetty S, Rosenblatt NJ. Structural integrity of custom-designed additive manufactured prosthetic sockets compared to traditional sockets. Results in Materials. 2024;21. doi:10.1016/j.rinma.2024.100549

17. Hotz A, Berardo-Cates A, Davis D, Fairhurst S, Nickel E. Development of a Standardized Mechanical Design and Testing Procedure for 3D-Printed, Patient-Specific Prosthetic Sockets. In: Proceedings of the 2026 Design of Medical Devices Conference, DMDC2026. ASME; 2026. doi:10.1115/DMD2026-1010

18. Campbell L, Lau A, Pousett B, Janzen E, Raschke SU. How infill percentage affects the ultimate strength of 3d-printed transtibial sockets during initial contact. Canadian Prosthetics and Orthotics Journal. 2018;1(2). doi:10.33137/cpoj.v1i2.30843

19. Pousett B, Lizcano A, Raschke SU. An investigation of the structural strength of transtibial sockets fabricated using conventional methods and rapid prototyping techniques. Canadian Prosthetics and Orthotics Journal. 2019;2(1). doi:10.33137/cpoj.v2i1.31008

20. Kon S, Yamamoto S. Toward a Population-Informed Framework for Structural Assessment of 3D-Printed Prosthetic Sockets. Bioengineering. 2026;13(11):1350. doi:10.3390/bioengineering13111350

21. Santi MG. From Artificial Intelligence-Assisted Design To Mechanical Testing Standardization: Methods For The Development And Validation Of Lower Limb Prosthetic Sockets. Ph.D. Universita degli Studi di Padova; 2027.

